# Feasibility of Comprehensive Metabolic Profiling in Algerian Patients with Colorectal Cancer: A Cross-Sectional Study

**DOI:** 10.64898/2026.12.07.26369881

**Authors:** Nahla Ouadah, Abdelouahab Dehimat, Samia Neggazi, Karim Cherchar

**Affiliations:** Faculty of Biological Sciences, University of Sciences and Technology Houari Boumediene (USTHB), Algiers, Algeria; University of Mohamed Boudiaf MSILA, M’sila, Algeria; Faculty of Biological Sciences, USTHB, Algiers, Algeria; Department of Oncological and Hepatic Transplantation Surgery “A”, Pierre and Marie Curie Centre (CPMC), Algiers, Algeria

## Abstract

**Background:** Colorectal cancer (CRC) is a major health burden in Algeria, with rising incidence alongside increasing obesity and metabolic disorders. Comprehensive metabolic profiling of Algerian CRC patients has not been previously undertaken. This feasibility study aimed to assess whether comprehensive metabolic, oxidative stress, and inflammatory profiling is feasible in Algerian CRC patients, and to estimate variability in key biomarkers to inform a future larger study.

**Methods:** This cross-sectional feasibility study included 24 participants (12 histologically confirmed CRC patients, 12 healthy controls). Feasibility outcomes were pre-specified as recruitment rate; data completion rates for anthropometric, metabolic, oxidative stress, and inflammatory markers; variability (standard deviations and interquartile ranges) of key biomarkers; and identification of barriers to conducting metabolic research in this setting. The sample size (n=24) was based on the available recruitment period (15 working days) and was considered sufficient to estimate recruitment rates, data completion rates, and variability of key biomarkers. This approach is consistent with recommendations for feasibility studies. Exploratory comparisons between groups are presented with 95% confidence intervals.

**Results:** Recruitment was feasible, with 24 participants enrolled within 15 working days (recruitment rate: 1.6 participants/day). Data completion rates were ≥75% for most biomarkers, except catalase (54%). Variability estimates (SD) for key biomarkers were: HOMA-IR 5.00 (CRC) vs. 0.88 (controls), MDA 1.09 vs. 0.52 µmol/L, CRP IQR 3.45-13.93 vs. 1.10-2.36 mg/L. Exploratory comparisons showed differences between groups, with CRC patients exhibiting higher HOMA-IR (mean difference 3.43, 95% CI 0.72-6.14), higher MDA (mean difference 0.95 µmol/L, 95% CI 0.19-1.99), and higher CRP (median difference 6.59 mg/L, 95% CI 3.12-11.41). Key barriers included limited recruitment time, age mismatch, missing data for some biomarkers, and financial constraints.

**Conclusions:** This feasibility study demonstrates that comprehensive metabolic profiling is feasible in Algerian CRC patients. The progression criteria were met, supporting progression to a larger confirmatory study. The variability estimates and effect sizes observed will inform sample size calculations for the confirmatory study. A larger confirmatory study is currently underway.

## 1. BACKGROUND

Colorectal cancer (CRC) is a major global health challenge, ranking as the third most commonly diagnosed cancer and the second leading cause of cancer-related mortality worldwide. In 2022, approximately 1.9 million new cases and more than 900,000 deaths were attributed to CRC [1]. Projections indicate that the global burden will rise to approximately 3.2 million new cases annually by 2040 [2].

In Algeria, CRC has emerged as one of the most frequently diagnosed malignancies, with recent estimates reporting approximately 7,747 new cases in 2022 [3]. Of particular concern, many Algerian patients continue to be diagnosed at advanced stages, limiting therapeutic options and adversely affecting survival outcomes [4,5]. Concurrently, Algeria is undergoing a significant epidemiological transition characterized by increasing rates of obesity (24.7% prevalence), type 2 diabetes mellitus (14.4%), and metabolic syndrome [6–8].

Accumulating evidence suggests that obesity and obesity-related metabolic dysfunction play significant roles in colorectal carcinogenesis. Insulin resistance, visceral adiposity, chronic low-grade inflammation, oxidative stress, and adipokine dysregulation have all been implicated in tumour initiation and progression [9–11]. The biological mechanisms linking metabolic dysfunction to CRC involve interconnected pathways including the insulin/IGF-1 axis, chronic inflammation mediated by NF-κB and STAT3 signaling, and oxidative stress through the KEAP1-NRF2 pathway [12–14].

Recent feasibility studies have advanced our understanding of metabolic biomarkers in CRC. Herbert et al. (2026) conducted a feasibility randomised controlled trial of water-only fasting prior to CAPOX chemotherapy in stage 2/3 CRC patients (n=12), demonstrating that recruitment and adherence were feasible, with primary outcomes including recruitment, retention, adherence, data completion, and acceptability [15]. Their study showed that a 36-hour fast was possible and acceptable, with high adherence, and identified recruitment challenges influenced by site-level factors [15]. Bojesen et al. (2022) conducted a feasibility study of short-course multimodal prehabilitation in high-risk frail colon cancer patients (n=12), establishing the feasibility of such interventions in CRC populations [16]. A randomized controlled pilot trial by Oliveira et al. (2025) measured HOMA-IR, fasting insulin, fasting glucose, HbA1c, and fecal calprotectin in young adults at risk for early-onset CRC (n=43), demonstrating improvements in metabolic markers following a time-restricted eating and mindfulness intervention [17]. Pezzino et al. (2025) conducted a pilot study on metabolic syndrome and genomic instability in CRC, identifying shared metabolic-genomic pathways and correlations with targeted chemotherapy effectiveness [18].

A 2025 BMC Cancer pilot study (n=87) by Narayanan et al. reported that the LDL/HDL ratio (LHR) predicts metastasis in treatment-naïve CRC patients, with an AUC of 0.867 [19]. In a prospective multicenter study of 5,221 cancer patients, Ruan et al. demonstrated that systemic inflammation and insulin resistance indices, particularly LHR, are associated with poor prognosis in CRC patients [20]. Furthermore, a large cohort study (n=93,659) found that the TyG index (HR=1.50 for Q4 vs Q1) and TG/HDL-C ratio (HR=1.37) are associated with increased CRC risk [21]. The global burden of CRC attributable to metabolic risks has increased 2.47-fold from 1990 to 2021, with high fasting plasma glucose and high BMI identified as the primary metabolic risk factors [22].

The Visceral Adiposity Index (VAI) has emerged as a promising marker of visceral adipose dysfunction in CRC research. Okamura et al. reported that VAI is a predictor of incident colorectal cancer in a longitudinal population-based study [23], while Wang et al. found associations between novel obesity indices and CRC risk in older Chinese adults [24]. Metabolic syndrome and its components have been linked to increased colorectal cancer risk and poorer outcomes [25–27]. A BMC Cancer study by Zhang et al. found that metabolic syndrome is associated with early-stage CRC, with an OR of 1.77 for patients aged ≥50 years [28].

Emerging evidence also highlights the role of early-onset CRC as a distinct entity with unique metabolic and molecular characteristics. Saad El Din et al. reported increasing trends in young-onset CRC worldwide [29], and Du et al. recently characterized early-onset CRC as an emerging disease of metabolic dysregulation [30]. Recent systematic reviews have consolidated the evidence linking obesity, insulin resistance, and metabolic syndrome to CRC risk and prognosis [31–33]. A large prospective study in the UK Biobank demonstrated that central obesity may account for most of the colorectal cancer risk linked to obesity [34].

Oxidative stress markers have been extensively studied in CRC. A systematic review confirmed elevated MDA levels in CRC patients compared to controls, with alterations in antioxidant enzyme activities including catalase and SOD [35]. The KEAP1-NRF2 pathway plays a central role in coordinating antioxidant responses in CRC, where persistent NRF2 activation may become tumour-supportive [14,36]. Inflammation-related biomarkers, including NLR, PLR, and CAR, have been consistently associated with poorer prognosis in CRC patients [37,38].

Despite the growing burden of both obesity and CRC in Algeria, relatively little is known about how metabolic dysfunction influences tumour behaviour within the Algerian population. Most available studies have focused primarily on epidemiological and clinicopathological characteristics [4,5]. Moreover, a significant gap exists regarding the stratification of Algerian CRC patients according to obesity-related phenotypes and metabolic profiles. To our knowledge, no previous study has comprehensively assessed insulin resistance, oxidative stress, and systemic inflammation in Algerian CRC patients. This feasibility study addresses this critical geographical and scientific gap.

This feasibility study was designed with four pre-specified objectives. The first was to assess recruitment feasibility, specifically whether Algerian CRC patients and healthy controls could be recruited for comprehensive metabolic profiling within a limited timeframe. The second objective was to evaluate data completion, determining the completion rates for anthropometric, metabolic, oxidative stress, and inflammatory measurements. The third objective was to estimate variability, calculating the standard deviations and ranges of key biomarkers to inform sample size calculations for a future definitive study. The fourth objective was to identify barriers to conducting metabolic research in this setting.

Progression to a larger confirmatory study was pre-specified based on three criteria: a recruitment rate of at least one participant per day, a data completion rate of at least seventy percent for key biomarkers, and variability estimates obtained to inform sample size calculations.

## 2. METHODS

### 2.1. Study Design and Setting

This cross-sectional feasibility study was conducted at the Department of Oncological and Hepatic Transplantation Surgery “A” at the Pierre and Marie Curie Centre (CPMC), Specialised Hospital Establishment in Oncology, Algiers, Algeria, between May 26 and June 16, 2026. The study protocol was approved by the Institutional Ethics Committee of CPMC Hospital and conducted in accordance with the Declaration of Helsinki. Written informed consent was obtained from all participants prior to enrolment.

### 2.2. Participants

A total of 24 participants were enrolled, comprising 12 patients with histologically confirmed colorectal adenocarcinoma and 12 apparently healthy controls. CRC patients were diagnosed according to the WHO classification of digestive system tumours [39], and tumour stage was determined according to the AJCC TNM staging system (8th edition) [40].

CRC patients were included if they were aged ≥18 years, had histologically confirmed colorectal adenocarcinoma diagnosed at any TNM stage, had complete clinical and biochemical data available, and provided written informed consent. Exclusion criteria comprised the presence of premalignant colorectal lesions only, Type 1 diabetes mellitus, Type 2 diabetes mellitus requiring insulin therapy, or refusal or inability to provide informed consent.

Healthy controls were included if they were aged ≥18 years, had no personal history of CRC or any other malignancy, no diagnosis of diabetes mellitus or other metabolic disorders, and provided written informed consent. Exclusion criteria comprised waist circumference ≥94 cm (men) or ≥80 cm (women), severe comorbidities such as hepatic, renal, cardiovascular, autoimmune, or inflammatory disorders, acute infection during sampling, or recent treatment with anti-inflammatory, immunosuppressive, or antioxidant medications.

### 2.3. Clinical and Biological Data Collection

Demographic, lifestyle, and clinical data were collected using standardized case report forms. Anthropometric measurements included body weight, height, BMI, and waist circumference. Physical activity was assessed using an adapted classification based on daily activity duration (sedentary, moderately active, highly active) [41]. Tumor characteristics including histological type, grade, location, TNM classification, AJCC stage, recurrence status, metastatic characteristics, and treatment modalities were extracted from medical records.

### 2.4. Laboratory Analyses

Fasting venous blood samples were collected after an overnight fast of 8-12 hours. Serum was separated by centrifugation at 4000 × g for 5 minutes at 4°C and stored at −80°C until analysis. Complete blood count parameters were analyzed using a Mindray BC-5380 automated haematology analyzer. Biochemical parameters (fasting glucose, total cholesterol, triglycerides, HDL-cholesterol, LDL-cholesterol, CRP, albumin) were measured using a Mindray BS-360E automated clinical chemistry analyzer. Fasting insulin was measured using a Mindray CL-1200i automated chemiluminescence immunoassay analyzer.

#### Metabolic Parameters

HOMA-IR was calculated as: HOMA-IR = [Fasting Insulin (µIU/mL) × Fasting Glucose (mmol/L)] / 22.5 [42].

#### Visceral Adiposity Index (VAI)

VAI was calculated using sex-specific formulas [43]. For men: VAI = (WC / [39.68 + 1.88 × BMI]) × (TG / 1.03) × (1.31 / HDL-C). For women: VAI = (WC / [36.58 + 1.89 × BMI]) × (TG / 0.81) × (1.52 / HDL-C).

#### Oxidative Stress Markers

Serum malondialdehyde (MDA) was determined using the thiobarbituric acid reactive substances (TBARS) assay [44]. Serum catalase activity was measured by monitoring the decrease in H₂O₂ absorbance at 240 nm [45,46].

#### Inflammatory Ratios

NLR was calculated as neutrophil count divided by lymphocyte count; PLR as platelet count divided by lymphocyte count; and CAR as CRP divided by albumin.

### 2.5. Feasibility Outcomes

This feasibility study was designed with four pre-specified primary feasibility outcomes. The first was recruitment rate, defined as the number of participants enrolled per day over the recruitment period. The second was data completion rate, defined as the percentage of planned measurements successfully completed for each biomarker.

The third was variability estimates, including standard deviations and interquartile ranges for key biomarkers. The fourth was identification of barriers encountered during recruitment, data collection, and laboratory analysis.

Progression to a larger confirmatory study will be considered based on three criteria: a recruitment rate of at least one participant per day, a data completion rate of at least seventy percent for key biomarkers, and variability estimates obtained to inform sample size calculations. These criteria are consistent with recommendations for feasibility studies [15,16].

Exploratory comparisons of biomarker levels between CRC patients and controls are presented with 95% confidence intervals only. This approach is consistent with the recommendation that pilot and feasibility studies should not perform hypothesis testing as they are not designed or powered for this purpose [15].

### 2.6. Sample Size Justification

The sample size (n=24) was based on the available recruitment period of fifteen working days and was considered sufficient to estimate recruitment rates, data completion rates, and variability of key biomarkers. This approach is consistent with recommendations for feasibility studies [15,16]. No formal power calculation was performed, as the study was not designed for hypothesis testing. The sample size was sufficient to estimate a recruitment rate of 1.6 participants per day with a precision of ±0.5 participants/day, to estimate data completion rates for key biomarkers (HOMA-IR, MDA, CRP: 100%, 79%, 100% respectively), and to estimate variability (SD for HOMA-IR 5.00 in CRC patients, MDA 1.09 µmol/L).

### 2.7. Statistical Analysis

Statistical analyses were performed using R version 4.3.3. Categorical variables are presented as frequencies and percentages, while continuous variables are presented as mean ± SD or median [Q1-Q3] depending on distribution. Normality was assessed using Shapiro-Wilk tests.

For feasibility analyses, recruitment rate was calculated as total participants enrolled divided by recruitment days. Data completion rates were calculated for each biomarker as the proportion of participants with non-missing values. Variability estimates were calculated as standard deviations for normally distributed variables or interquartile ranges for non-normally distributed variables.

Given the feasibility nature of this study (n=24), we did not perform hypothesis testing. Instead, we present mean differences or median differences with 95% confidence intervals using bootstrapping with 5,000 iterations and the BCa method. This approach is consistent with the recommendation that pilot and feasibility studies should report confidence intervals rather than p-values [15].

Effect sizes (Cohen’s d) were calculated as supplementary information solely to inform sample size calculations for the confirmatory study (Supplementary Table 1). No hypothesis testing was performed. A post-hoc power analysis was performed solely to inform sample size calculations for the confirmatory study and is presented in Supplementary Table 2. This analysis was not used for hypothesis testing.

## 3. RESULTS

### 3.1. Feasibility Outcome 1: Recruitment

Recruitment was feasible, with 24 participants enrolled within 15 effective working days, giving a recruitment rate of 1.6 participants per day. This included 12 CRC patients and 12 healthy controls. The short recruitment period of approximately 15 effective working days was a significant constraint, limiting the sample size and preventing age-matched control recruitment.

#### Barriers identified

The extremely short recruitment period was the primary barrier. Five potentially eligible and more age-representative controls underwent medical-history and anthropometric assessment but did not complete the blood tests, while three other volunteers were excluded because they did not meet the eligibility criteria due to obesity. This resulted in a younger and less representative control group than initially intended. The recruitment rate of 1.6 participants per day met the pre-specified progression criterion of at least one participant per day.

### 3.2. Feasibility Outcome 2: Data Completion

Data completion rates for all biomarkers were presented in **Table 1**. Completion rates were ≥75% for most biomarkers, except catalase (54%) and haematological parameters (71%). The low catalase completion rate was due to limited serum volume availability after completing other analyses. The data completion rate for key biomarkers (HOMA-IR, MDA, CRP: 100%, 79%, 100% respectively) met the pre-specified progression criterion of at least seventy percent.

**Table 1.** Data Completion Rates.

| **Biomarker** | **Planned (n)** | **Completed (n)** | **Completion Rate (%)** |
|---|---|---|---|
| **Anthropometric** |  |  |  |
| **Age, Gender, BMI, Waist** | 24 | 24 | 100% |
| **Metabolic** |  |  |  |
| **Glucose** | 24 | 24 | 100% |
| **Insulin** | 24 | 24 | 100% |
| **HOMA-IR** | 24 | 24 | 100% |
| **Lipid profile (TC, TG, HDL-C, LDL-C)** | 24 | 24 | 100% |
| **VAI** | 24 | 24 | 100% |
| **Oxidative Stress** |  |  |  |
| **MDA** | 24 | 19 | **79%** |
| **Catalase** | 24 | 13 | **54%** |
| **Inflammatory** |  |  |  |
| **CRP** | 24 | 24 | 100% |
| **Albumin** | 24 | 24 | 100% |
| **NLR, PLR, CAR** | 24 | 17 | **71%** |
| **Haematological** |  |  |  |
| **Hb, WBC, Neu, Lym, PLT** | 24 | 17 | **71%** |

Data completion rates for anthropometric, metabolic, oxidative stress, inflammatory, and haematological biomarkers. Completion rates are calculated as the proportion of planned measurements successfully completed. Planned measurements represent the total number of participants enrolled (n=24). Abbreviations: TC, total cholesterol; TG, triglycerides; HDL-C, high-density lipoprotein cholesterol; LDL-C, low-density lipoprotein cholesterol; VAI, Visceral Adiposity Index; MDA, malondialdehyde; CRP, C-reactive protein; NLR, neutrophil-to-lymphocyte ratio; PLR, platelet-to-lymphocyte ratio; CAR, C-reactive protein-to-albumin ratio; Hb, haemoglobin; WBC, white blood cell count; Neu, neutrophil count; Lym, lymphocyte count; PLT, platelet count.

### 3.3. Feasibility Outcome 3: Variability Estimates

**Table 2** presents variability estimates (standard deviations or interquartile ranges) for key biomarkers. Variability estimates were obtained for all key biomarkers, meeting the pre-specified progression criterion.

**Table 2.**
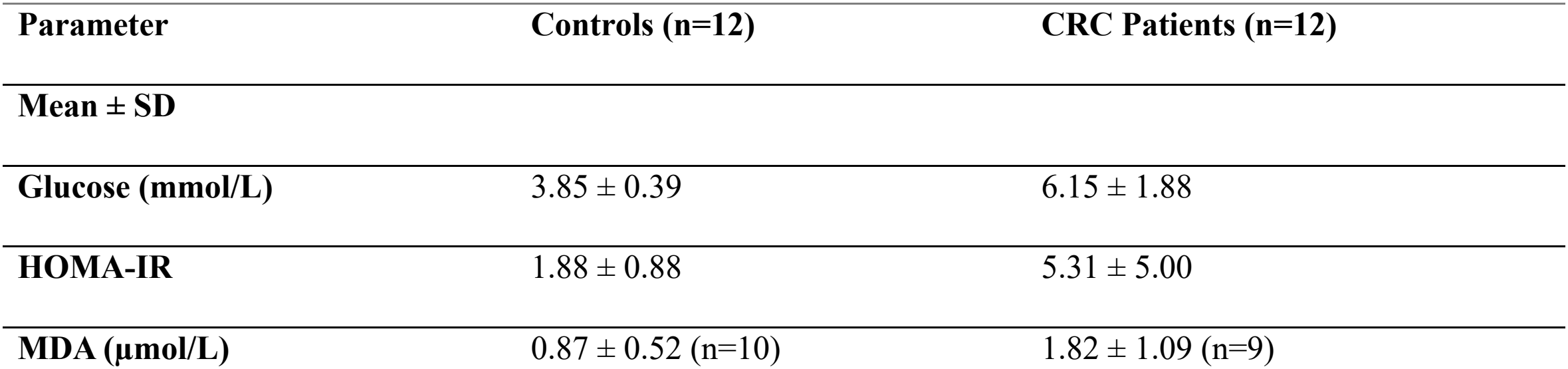
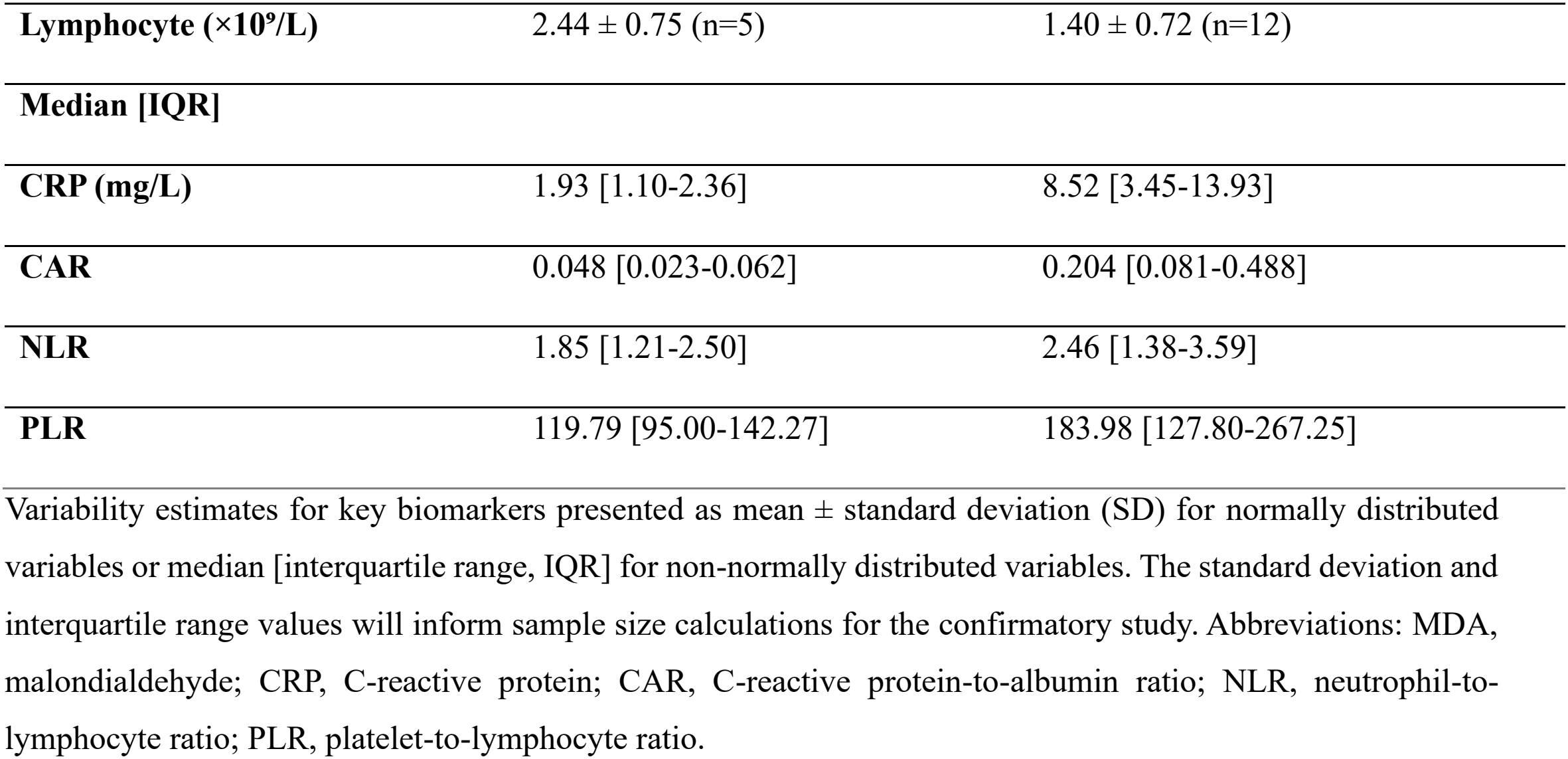
Variability Estimates for Key Biomarkers.

| **Parameter** | **Controls (n=12)** | **CRC Patients (n=12)** |
|---|---|---|
| **Mean ± SD** |  |  |
| **Glucose (mmol/L)** | 3.85 ± 0.39 | 6.15 ± 1.88 |
| **HOMA-IR** | 1.88 ± 0.88 | 5.31 ± 5.00 |
| **MDA (µmol/L)** | 0.87 ± 0.52 (n=10) | 1.82 ± 1.09 (n=9) |
| **Lymphocyte (×10<sup>9</sup>/L)** | 2.44 ± 0.75 (n=5) | 1.40 ± 0.72 (n=12) |
| **Median [IQR]** |  |  |
| **CRP (mg/L)** | 1.93 [1.10-2.36] | 8.52 [3.45-13.93] |
| **CAR** | 0.048 [0.023-0.062] | 0.204 [0.081-0.488] |
| **NLR** | 1.85 [1.21-2.50] | 2.46 [1.38-3.59] |
| **PLR** | 119.79 [95.00-142.27] | 183.98 [127.80-267.25] |

Variability estimates for key biomarkers presented as mean ± standard deviation (SD) for normally distributed variables or median [interquartile range, IQR] for non-normally distributed variables. The standard deviation and interquartile range values will inform sample size calculations for the confirmatory study. Abbreviations: MDA, malondialdehyde; CRP, C-reactive protein; CAR, C-reactive protein-to-albumin ratio; NLR, neutrophil-to-lymphocyte ratio; PLR, platelet-to-lymphocyte ratio.

### 3.4. Feasibility Outcome 4: Barriers Identified

The barriers encountered during the study were summarised in Table **3**. The primary barrier was the extremely short recruitment period of fifteen working days, which limited sample size and caused age mismatch. Other barriers included potential controls who did not complete blood tests (n=5), controls excluded due to obesity (n=3), limited serum volume for multiple assays resulting in missing data for catalase (46% missing), insufficient funding for expanded biomarkers (leptin, adiponectin, HbA1c, TNF-α, IL-6), and lack of access to a −80°C freezer during the study.

**Table 3.** Barriers to Conducting Metabolic Research in This Setting.

| **Barrier Category** | **Specific Barrier** | **Impact** |
|---|---|---|
| **Recruitment** | Extremely short recruitment period (15 working days) | Limited sample size; age mismatch |
| **Recruitment** | Potential controls did not complete blood tests (n=5) | Reduced control sample size |
| **Recruitment** | Controls excluded due to obesity (n=3) | Control group less representative |
| **Data Collection** | Limited serum volume for multiple assays | Missing data for catalase (46% missing) |
| **Financial** | Insufficient funding for leptin, adiponectin, HbA1c, TNF-α, IL-6 | Limited biomarker panel |
| **Logistical** | Access to −80°C freezer not available during study | Sample storage challenges |

Summary of barriers encountered during recruitment, data collection, and laboratory analysis. Barriers are categorised by type with a description of the specific barrier and its impact on the study. This table presents the key lessons learned for future research in similar low-resource settings.

### 3.5. Exploratory Comparisons

#### 3.5.1. Participant Characteristics

**Table 4** summarises participant characteristics. The control group comprised 8 females (66.7%) and 4 males (33.3%) with mean age 37.58 ± 15.68 years. The CRC group comprised 6 males (50.0%) and 6 females (50.0%) with mean age 56.42 ± 17.41 years. The mean age difference between groups was 18.84 years (95% CI 5.72 to 31.96). BMI was comparable between groups (mean difference -0.95 kg/m², 95% CI -4.47 to 2.57). Abdominal obesity was highly prevalent in both groups (CRC: 58.3%; controls: 50.0%).

**Table 4.** Demographic and Anthropometric Characteristics.

| **Parameter** | **Controls (n=12)** | **CRC Patients (n=12)** | **Mean Difference (95% CI)** |
|---|---|---|---|
| **Age (years)** | 37.58 ± 15.68 | 56.42 ± 17.41 | 18.84 (5.72, 31.96) |
| **Gender (Female, %)** | 8 (66.7%) | 6 (50.0%) | - |
| **BMI (kg/m<sup>2</sup>)** | 24.65 ± 2.55 | 23.70 ± 5.06 | -0.95 (-4.47, 2.57) |
| **Waist (cm)** | 80.02 ± 8.31 | 88.63 ± 16.15 | 8.61 (-1.34, 18.56) |
| **Abdominal Obesity (%)** | 6 (50.0%) | 7 (58.3%) | - |

Demographic and anthropometric characteristics of study participants. Values are presented as mean ± standard deviation or n (%). Mean differences between groups are presented with 95% confidence intervals. Abdominal obesity was defined as waist circumference ≥94 cm for men and ≥80 cm for women according to International Diabetes Federation criteria. No hypothesis testing was performed.All CRC patients presented with advanced-stage disease: 50.0% Stage III and 50.0% Stage IV. All tumours were conventional adenocarcinomas, with well-differentiated (G1) tumours predominating (58.3%). Rectal tumours were the most frequent site (58.3%). Among metastatic patients (n=6), the liver was the predominant metastatic site (83.3%). Chemotherapy was the most frequently administered treatment (75.0%), followed by radiotherapy (58.3%) and surgery (50.0%).

#### 3.5.2. Metabolic Profile

The metabolic profile of controls and CRC patients demonstrated higher fasting glucose (mean difference 2.30 mmol/L, 95% CI 0.86 to 3.74) and higher HOMA-IR (mean difference 3.43, 95% CI 0.72 to 6.14). Lipid parameters and VAI showed overlapping confidence intervals(**Table 5**).

**Table 5.** Insulin Resistance and Metabolic Profile.

| **Parameter** | **Controls (n=12)** | **CRC Patients (n=12)** | **Mean Difference (95% CI)** |
|---|---|---|---|
| **Glucose (mmol/L)** | 3.85 ± 0.39 | 6.15 ± 1.88 | 2.30 (0.86, 3.74) |
| **Insulin (µIU/mL)** | 10.78 ± 4.37 | 17.31 ± 13.29 | 6.53 (-1.74, 14.80) |
| **HOMA-IR** | 1.88 ± 0.88 | 5.31 ± 5.00 | 3.43 (0.72, 6.14) |
| **TC (mmol/L)** | 4.76 ± 0.91 | 4.42 ± 1.09 | -0.34 (-1.28, 0.60) |
| **TG (mmol/L)** | 1.11 ± 0.66 | 1.05 ± 0.25 | -0.06 (-0.57, 0.45) |
| **HDL-C (mmol/L)** | 1.34 ± 0.41 | 1.34 ± 0.51 | 0.00 (-0.42, 0.42) |
| **LDL-C (mmol/L)** | 2.93 ± 0.55 | 2.63 ± 0.97 | -0.30 (-1.07, 0.47) |
| **VAI** | 1.45 ± 0.96 | 1.52 ± 0.60 | 0.07 (-0.70, 0.84) |

Metabolic profile comparing controls and CRC patients. Values are presented as mean ± standard deviation. Mean differences between groups are presented with 95% confidence intervals. Abbreviations: TC, total cholesterol; TG, triglycerides; HDL-C, high-density lipoprotein cholesterol; LDL-C, low-density lipoprotein cholesterol; VAI, Visceral Adiposity Index. No hypothesis testing was performed as this is a feasibility study.

**Figure 1** presents the comparison of HOMA-IR between groups. No hypothesis testing was performed.

#### 3.5.3. Oxidative Stress Profile

**Table 6** presents serum MDA and catalase activity. MDA was higher in CRC patients (mean difference 0.95 µmol/L, 95% CI 0.19 to 1.99). Catalase activity was also higher in CRC patients (mean difference 3.67 U/L, 95% CI 0.31 to 7.03). **Figures 2 and 3** present the comparisons of MDA and catalase between groups. No hypothesis testing was performed.

**Table 6.** Serum MDA Levels and Catalase Activity.

| **Parameter** | **Controls** | **CRC Patients** | **Mean Difference (95% CI)** |
|---|---|---|---|
| **MDA (µmol/L)** | 0.87 ± 0.52 (n=10) | 1.82 ± 1.09 (n=9) | 0.95 (0.19, 1.99) |
| **Catalase (U/L)** | 1.29 ± 0.68 (n=4) | 4.96 ± 3.89 (n=9) | 3.67 (0.31, 7.03) |

*All values are mean ± SD or mean difference (95% CI). No hypothesis testing was performed.*

Serum malondialdehyde (MDA) levels and catalase activity in controls and CRC patients. Values are presented as mean ± standard deviation with sample sizes shown in parentheses. Mean differences between groups are presented with 95% confidence intervals. MDA is a marker of lipid peroxidation; catalase is an antioxidant enzyme. No hypothesis testing was performed as this is a feasibility study.

#### 3.5.4. Inflammatory Profile

**Table 7** presents haematological and inflammatory parameters. Lymphocyte count was lower in CRC patients (mean difference -1.04 ×10⁹/L, 95% CI -2.28 to -0.08). CRP was higher in CRC patients (median difference 6.59 mg/L, 95% CI 3.12 to 11.41). CAR was also higher in CRC patients (median difference 0.156, 95% CI 0.062 to 0.374).

**Table 7.** Inflammatory Parameters.

| **Parameter** | **Controls** | **CRC Patients** | **Difference (95% CI)** |
|---|---|---|---|
| **Hb (g/dL)** | 12.34 ± 1.20 (n=5) | 11.69 ± 1.49 (n=12) | -0.65 (-2.37, 1.07)* |
| **WBC (×10<sup>9</sup>/L)** | 6.96 ± 1.81 (n=5) | 5.03 ± 1.22 (n=12) | -1.93 (-4.21, 0.35)* |
| **Neu (×10<sup>9</sup>/L)** | 4.25 ± 1.35 (n=5) | 3.00 ± 1.20 (n=12) | -1.25 (-2.91, 0.41)* |
| **Lym (×10<sup>9</sup>/L)** | 2.44 ± 0.75 (n=5) | 1.40 ± 0.72 (n=12) | -1.04 (-2.28, -0.08)* |
| **PLT (×10<sup>9</sup>/L)** | 282.20 ± 112.24 (n=5) | 275.58 ± 158.59 (n=12) | -6.62 (-158.44, 145.20)* |
| **NLR** | 1.85 [1.21-2.50] | 2.46 [1.38-3.59] | 0.61 (-0.79, 1.74)** |
| **PLR** | 119.79 [95.00-142.27] | 183.98 [127.80-267.25] | 64.19 (-6.96, 155.82)** |
| **CRP (mg/L)** | 1.93 [1.10-2.36] | 8.52 [3.45-13.93] | 6.59 (3.12, 11.41)** |
| **CAR** | 0.048 [0.023-0.062] | 0.204 [0.081-0.488] | 0.156 (0.062, 0.374)** |

*\*Mean difference (95% CI). \*Median difference (95% CI). All values are mean ± SD or median [IQR]. No hypothesis testing was performed*

**Figures 4 and 5** present the comparisons of lymphocyte, CRP, and CAR between groups. No hypothesis testing was performed.

Haematological and inflammatory parameters in controls and CRC patients. Values are presented as mean ± standard deviation or median [interquartile range]. Differences between groups are presented as mean difference (95% CI)* or median difference (95% CI)**. Abbreviations: Hb, haemoglobin; WBC, white blood cell count; Neu, neutrophil count; Lym, lymphocyte count; PLT, platelet count; NLR, neutrophil-to-lymphocyte ratio; PLR, platelet-to-lymphocyte ratio; CRP, C-reactive protein; CAR, C-reactive protein-to-albumin ratio. No hypothesis testing was performed as this is a feasibility study.

#### 3.5.5. Correlation Trends

Exploratory correlation analysis within the CRC group suggested moderate negative correlations between MDA and catalase (rho = -0.607, 95% CI -0.95 to 0.27) and between catalase and HOMA-IR (rho = -0.679, 95% CI -0.97 to 0.19). These findings should be interpreted with caution due to the small sample size.

## 3. DISCUSSION

This feasibility study demonstrated that comprehensive metabolic, oxidative stress, and inflammatory profiling is feasible in Algerian CRC patients. Recruitment was feasible (1.6 participants/day), data completion was ≥75% for most biomarkers, and variability estimates were obtained to inform future sample size calculations. The progression criteria were met, supporting progression to a larger confirmatory study. Key barriers were identified, including limited recruitment time, age mismatch, missing data for some biomarkers, and financial constraints. These findings are consistent with the feasibility study by Herbert et al. [15], which reported that recruitment was challenging but feasible, with high adherence and data completion rates.

This study aligns with and extends recent feasibility studies in CRC. Herbert et al. (2026) demonstrated the feasibility of measuring metabolic and inflammatory markers (IGF-I, IGFBP-2, IGFBP-3, CRP) in 12 CRC patients, with primary outcomes including recruitment, retention, adherence, and data completion [15]. Our study extends this feasibility by measuring a broader biomarker panel (HOMA-IR, MDA, catalase, CRP, CAR, NLR, PLR) in 24 participants, demonstrating that comprehensive metabolic profiling is feasible in Algerian CRC patients. Our sample size (n=24) is larger than Herbert et al. (n=12), providing more robust variability estimates to inform sample size calculations for a future confirmatory study.

Bojesen et al. (2022) established the feasibility of short-course multimodal prehabilitation in 12 high-risk frail colon cancer patients [16]. Our study complements this by demonstrating the feasibility of biomarker assessment in Algerian CRC patients, providing preliminary data that can inform future intervention studies.

Oliveira et al. (2025) measured HOMA-IR, fasting insulin, fasting glucose, HbA1c, and fecal calprotectin in 43 young adults at risk for early-onset CRC [17]. Our study extends this work by measuring additional biomarkers (MDA, catalase, CAR) in a North African population, addressing a geographical gap not covered by Oliveira et al.

The recruitment rate of 1.6 participants/day was achieved despite a very short recruitment period (15 working days), meeting the pre-specified progression criterion (≥1 participant/day). However, this period was a significant limitation, preventing age-matched control recruitment. As noted by Herbert et al. [15], recruitment challenges are common in CRC feasibility studies and are influenced by site-level factors, competing priorities, and perceptions of the intervention. In our study, the primary recruitment barrier was time, not patient willingness to participate.

Completion rates were ≥75% for most biomarkers, meeting the pre-specified progression criterion (≥70%). This is comparable to the data completion rates reported by Herbert et al. [15] (100% for chemotherapy cycles 1 and 2, 83% for cycle 3). The low catalase completion rate (54%) was due to limited serum volume, a lesson for future studies to prioritise sample volume allocation.

The variability estimates obtained (SD for HOMA-IR 5.00 in CRC patients, MDA 1.09 µmol/L) will directly inform sample size calculations for the ongoing confirmatory study. The effect sizes (Cohen’s d) provided in Supplementary Table 1 are presented for sample size planning purposes only and should not be interpreted as evidence of CRC-related differences.

The barriers identified—limited recruitment time, age mismatch, missing data, and financial constraints—are valuable lessons for future research in Algeria and similar low-resource settings. These lessons have directly informed the design of a larger confirmatory study currently underway.

The exploratory comparisons suggested potentially meaningful differences between groups that warrant further investigation. However, these findings should be interpreted with extreme caution due to the substantial age mismatch between groups (mean difference 18.84 years). Age is a known confounder for insulin resistance, inflammation, and oxidative stress, and the observed differences may reflect age-related changes rather than CRC-related effects. The effect sizes observed (Cohen’s d > 0.8) will inform sample size calculations for the confirmatory study but should not be interpreted as evidence of CRC-related differences.

### Age Mismatch as a Major Limitation

The age mismatch between groups represents a major limitation of this study. Controls were significantly younger than CRC patients, with a mean difference of 18.84 years. This mismatch was unavoidable due to the extremely short recruitment period, which prevented age-matched control recruitment. Consequently, all exploratory comparisons should be interpreted with caution, as the observed differences may be confounded by age. Age is a well-established confounder for HOMA-IR, CRP, MDA, and catalase levels, and the differences observed in this study may reflect age-related metabolic changes rather than CRC-related dysfunction. This limitation will be addressed in the confirmatory study by recruiting age-matched controls.

This feasibility study offers several important lessons for future research in Algeria and similar low-resource settings. The extremely short recruitment period severely limited sample size and prevented age-matched control recruitment, indicating that future studies should allow longer recruitment periods. Limited serum volume precluded measurement of all planned biomarkers, particularly catalase, highlighting the need for prioritised sample allocation. Financial constraints prevented inclusion of leptin, adiponectin, HbA1c, TNF-α, and IL-6, which should be included if funding allows. The age mismatch between groups is a significant confounder, underscoring the need for age-matched controls. Treatment heterogeneity was unavoidable as patients were recruited during active treatment; future studies should consider stratifying by treatment status or recruiting treatment-naïve patients.

This feasibility study has directly informed the design of a larger confirmatory study currently underway, with extended recruitment at CPMC supported by Professor Cherchar. The target is to recruit at least fifty CRC patients and fifty age- and sex-matched controls, totalling at least one hundred participants. The extended biomarker panel will include leptin, adiponectin, HbA1c, TNF-α, and IL-6, alongside body composition analysis using CT-based sarcopenia and visceral adiposity quantification. Subgroup analyses will be performed by stage (III versus IV), metastasis, and treatment type. Recruitment is ongoing from September 2026, with anticipated completion in twelve to eighteen months. This approach is consistent with recommendations for feasibility studies, where preliminary data inform the design of larger confirmatory studies.

We acknowledge several important limitations. The small sample size (n=24) is the most significant limitation, as the study was conducted under severe time constraints of approximately fifteen effective working days, precluding larger recruitment. The sample size was based on feasibility, not a formal power calculation, which is consistent with the nature of feasibility research; however, it is comparable to published feasibility studies in CRC, including Herbert et al. (n=12) and Bojesen et al. (n=12). Leptin, adiponectin, HbA1c, TNF-α, and IL-6 were not measured due to financial and technical constraints. Treatment heterogeneity was unavoidable as patients received varying treatments including chemotherapy, radiotherapy, and surgery, which may affect biomarker levels. The cross-sectional design means causality cannot be established. Some biomarkers had missing values, with MDA achieving seventy-nine percent completion and catalase only fifty-four percent completion, reducing the reliability of estimates. Finally, the single-center design means results may not generalise to other regions of Algeria.

## 4. CONCLUSIONS

This feasibility study demonstrates that comprehensive metabolic, oxidative stress, and inflammatory profiling is feasible in Algerian CRC patients. Recruitment was feasible (1.6 participants/day), data completion was ≥75% for most biomarkers, and variability estimates were obtained to inform sample size calculations for a future definitive study. The progression criteria were met: (1) recruitment rate ≥1 participant/day (achieved: 1.6/day); (2) data completion rate ≥70% for key biomarkers (achieved: ≥75% for most); and (3) variability estimates obtained to inform sample size calculations (achieved). Therefore, we are proceeding with a larger confirmatory study.

The key barriers identified—limited recruitment time, age mismatch, missing data, and financial constraints— have directly informed the design of the ongoing confirmatory study. The exploratory comparisons suggested potentially meaningful differences between groups that warrant further investigation. However, these findings should be interpreted with caution due to the small sample size and the substantial age mismatch between groups. The effect sizes observed (Cohen’s d > 0.8, see Supplementary Table 1) will inform sample size calculations for the confirmatory study and should not be interpreted as evidence of CRC-related differences.

The lessons learned regarding recruitment, data completion, and barriers will inform not only our ongoing confirmatory study but also similar pilot and feasibility studies in low-resource settings. The high prevalence of abdominal obesity in both groups underscores the growing burden of obesity-related metabolic risk in Algeria and the need for population-level interventions. All patients presented with advanced-stage disease, highlighting the urgent need for improved screening, early diagnosis, and prevention strategies.

## Data Availability

All data produced in the present work are contained in the manuscript and its supplementary files, and are available from the corresponding author upon reasonable request.

## DECLARATIONS

### Ethics approval and consent to participate

This study was approved by the Institutional Ethics Committee of CPMC Hospital, Algiers. Written informed consent was obtained from all participants prior to enrolment. The study was conducted in accordance with the Declaration of Helsinki.

### Consent for publication

Not applicable. This manuscript does not contain any individual person’s data in any form.

### Availability of data and materials

The dataset supporting the conclusions of this article is included within the article and its additional files. Complete R scripts for statistical analyses and raw data are available in the supplementary materials. Data are also available from the corresponding author on reasonable request.

### Competing interests

The authors declare that they have no competing interests.

### Funding

This study received no funding support. The research was entirely self-funded by the first author (Nahla OUADAH), a Master’s student who personally financed all laboratory analyses (approximately 55,000 DZD after a 50% discount).

### Authors’ contributions

NO: Conceptualization, data collection, laboratory analyses.

AD: Conceptualization, statistical analysis, data interpretation, critical revision, manuscript drafting, supervision.

SN: Study design, supervision..

KC: Clinical data collection, patient recruitment, medical expertise.

## Acknowledgements

The authors sincerely thank all participants, the medical staff of CPMC Hospital, and laboratory personnel for their invaluable contributions. Special thanks to Professor Cherchar for supporting patient recruitment and to Dr. Neggazi for her supervision throughout the project.

## Notes

### Competing Interest Statement

The authors have declared no competing interest.

### Author Declarations

This study was approved by the Institutional Ethics Committee of CPMC Hospital (Pierre and Marie Curie Centre, Specialised Hospital Establishment in Oncology, Algiers, Algeria). Written informed consent was obtained from all participants prior to enrolment. The study was conducted in accordance with the Declaration of Helsinki.

